# Modelling the impact of enhanced PrEP and STI testing among men who have sex with men in Bali, Indonesia

**DOI:** 10.64898/2026.12.03.26369532

**Authors:** Ben B. Hui, Benjamin R. Bavinton, Kathy Petoumenos, I. Ketut Agus Somia, Evy Yunihastuti, Richard T. Gray

## Abstract

**Background:** Men who have sex with men (MSM) in Bali, Indonesia, report high rates of HIV and other sexually transmitted infections (STIs). Barriers to effective STI management have contributed to low uptake of HIV pre-exposure prophylaxis (PrEP) and limited STI testing. We used mathematical modelling to assess the potential impact of increased PrEP uptake and STI testing among MSM in Bali.

**Methods:** We developed an individual-based model to simulate transmission of HIV, *Neisseria gonorrhoeae* (NG), *Chlamydia trachomatis* (CT), and *Treponema pallidum* (TP) among MSM in Bali. The model simulated a program in which individuals diagnosed with HIV immediately initiated antiretroviral therapy (ART), while HIV-negative individuals were offered PrEP and encouraged to continue PrEP following STI diagnosis and treatment. We estimated reductions in HIV incidence and STI prevalence compared with a status quo scenario.

**Results:** Prior to the intervention, the model predicted incidence rates (per 100 person-years) of 5.2 for HIV and 12.1 for TP, and prevalence of 17.1% and 33.6% for rectal NG and CT, respectively. Enhancing PrEP uptake at current testing levels could reduce HIV incidence by 65% over five years. If 25% of infrequently tested MSM also underwent annual HIV and STI testing, the prevalence of HIV, TP, NG, and CT would decline by 41%, 23%, 9%, and 21%, respectively.

**Conclusions:** Improving PrEP uptake and expanding HIV/STI testing coverage could substantially reduce HIV incidence and STI prevalence among MSM in Bali. These findings highlight the value of integrated and expanded HIV/STI services for key populations.

**Summary:** Enhanced PrEP uptake reduced HIV incidence by 65% in modelling analyses, with additional reductions in HIV, syphilis, gonorrhoea, and chlamydia achieved through expanded HIV/STI testing.

## Introduction

In Indonesia, the HIV epidemic among men who have sex with men (MSM) has escalated rapidly, with national prevalence rising from 5.3% in 2007 to 21.9% in 2023, compared to less than 0.5% in the general population. Other sexually transmitted infections (hereafter referred to as STIs), including *Treponema pallidum* (TP), *Neisseria gonorrhoeae* (NG), and *Chlamydia trachomatis* (CT), are also prevalent, with over 10% of MSM reported to have tested positive for at least one STI in a national survey.^1^ Although recent national surveillance has only focused on HIV and syphilis due to resource constraints,^2^ historical and small-scale studies suggest that other STIs remain widespread.^1,3–5^ These trends highlight the urgent need for targeted interventions to address the elevated STI burden among Indonesian MSM.

This growing burden is exacerbated by structural and social barriers. MSM in Indonesia face widespread stigma, discrimination, and legal challenges when accessing healthcare.^6–11^ HIV management is further complicated by the reliance on state healthcare institutions for antiretroviral treatment (ART), where patients are often required to access services in settings not specifically designed for MSM populations, thereby exposing them to high levels of stigma.^9,12^ These factors contribute to low rates of HIV testing, limited STI screening, and poor uptake of HIV pre-exposure prophylaxis (PrEP).

The Indonesian island province of Bali is among the six regions most affected by HIV in the country.^13^ In the first quarter of 2025, the HIV positivity rate in Bali was 2% (twice the national average), with over 70% of new diagnoses occurring among MSM.^14^ Although comprehensive data on HIV and STI incidence among MSM remains limited, findings from the PRIA Bali cohort study conducted during the 2021-2022 period reported an STI prevalence of 45% (including syphilis, gonorrhoea and chlamydia), and an HIV incidence rate of 5.2 per 100 person-years.^3^ A retrospective cohort study conducted during 2017-2019 estimated HIV incidence in Bali to range from 6.4 to 11.2 per 100 person-years.^13^ Despite these high rates, PrEP awareness remains low,^15^ and only about 35% of MSM undergo regular HIV/STI testing.^1,3^ A combined approach that increases PrEP uptake and expands STI testing coverage could substantially reduce transmission rates, interrupt infection chains, and improve sexual health outcomes in this high-risk population.

To understand the impact of earlier HIV ART initiation, PrEP scale-up, and expanded STI testing among MSM in Bali, we used mathematical modelling to evaluate two key strategies: (1) increasing PrEP awareness and uptake through HIV/STI testing, and (2) expanding annual HIV/STI testing coverage, particularly among MSM who are infrequently tested. By simulating these interventions over a five-year period, we aimed to quantify their potential to reduce HIV and STI incidence and inform future public health policy.

## Materials and Methods

We developed an individual-based model to simulate HIV and STI transmission among the MSM population in Bali. The model represents a population of 14,000 MSM, based on regional size estimates from 2012.^16^ The model captures the formation and dissolution of sexual partnerships, transmission of HIV and STIs within these partnerships, and the effects of interventions. The sexual network structure within the model was informed by behavioural data from Bali where sexual networks are dense and highly interconnected, with over 37% of MSM reporting more than 10 sexual partners annually, and approximately 20% of sexual networks exhibiting interconnected partnerships.^17,18^

The model was implemented in the Java programming language and is available under an open-access license: https://github.com/The-Kirby-Institute/Launcher_Indonesia. Technical specifications and parameter details are provided in the supplementary material. Simulations were conducted on the high-performance computer facilities at UNSW Sydney, Computer Cluster Katana (DOI: 10.26190/669X-A286).

### Data and model calibration

Model calibration was based on incidence and prevalence data from the PRIA Bali cohort study,^3^ which reported an HIV incidence of 5.2 (95% CI: 2.7-10.0) per 100 person-years (PY), a syphilis incidence of 9.4 (IQR: 5.8-15.3) per 100 PY, and baseline prevalences of rectal gonorrhoea and chlamydia at 8.0% and 22.0%, respectively. These data informed baseline assumptions for PrEP uptake and the prevalence of HIV and each STI in the model. Full calibration details and parameter values are provided in the supplementary material.

Data on testing for chlamydia, gonorrhoea, and syphilis are limited due to incomplete reporting.^5^ In our baseline model, we assumed that 6% of MSM have never been tested for HIV, while 34% are tested annually for both HIV and syphilis, based on national surveys and PRIA Bali data.^1,3^ We also assumed 35% of MSM receive routine check-ups every three months where HIV and STI testing occurs.^1^ We classified the remaining 65% as infrequently tested MSM.

### Scenarios

We simulated two primary intervention scenarios and compared them against a status-quo baseline. For each scenario, 1,000 model simulations were run for the equivalent of ten years and outcomes were assessed. The primary outcomes were the number of new HIV cases averted and changes to STI prevalences relative to the status quo scenario.

#### Status-quo: No new interventions

In this scenario, we assumed PrEP uptake following HIV or STI testing remained unchanged, with 44% initiating PrEP after testing and only 16% remained on PrEP after 12 months (corresponds to a mean duration of 196 days),^19^ and HIV and STI testing coverage was maintained at baseline levels (34% tested annually for HIV and syphilis; 35% tested for all other STIs every three months).

#### Intervention 1: Enhanced PrEP uptake through HIV/STI testing

Individuals who tested HIV-negative were assumed to initiate and consistently use PrEP until the end of simulation, while those diagnosed with HIV were assumed to immediately initiate and remain on ART. For modelling purposes, PrEP and ART were assumed to be 100% effective in preventing HIV transmission, with no effect on the transmission of other STIs. We simulated scenarios in which 60% and 90% of individuals who tested HIV-negative initiated and consistently used PrEP.

#### Intervention 2: Intervention 1 + Expanding HIV/STI testing coverage

Building on Intervention 1, this scenario increased annual HIV and STI testing coverage among infrequently tested MSM (defined as those who test less than once every three months prior to intervention). We simulated scenarios in which 60% of individuals who tested HIV-negative initiated and consistently used PrEP, while annual HIV/STI testing coverage among infrequently tested MSM (65% of the population) was increased to 10%, 25%, or 50%.

## Results

### Status quo baseline model

Under the status-quo scenario, the model estimated an HIV incidence of 5.0 per 100 person-years (PY) (IQR: 4.8-5.3) and a syphilis incidence of 12.1 per 100 PY (IQR: 11.2-12.9). The model also produced prevalence estimates for rectal gonorrhoea and chlamydia of 17.1% (IQR: 16.7-17.5%) and 33.6% (IQR: 32.5-34.7%), respectively. While incidence rates for gonorrhoea and chlamydia were not directly measured in PRIA Bali study, the model estimated them at 508.2 (IQR: 496.8-518.0) and 54.8 (IQR: 52.5-57.2) per 100 PY, respectively.

### Enhanced PrEP uptake through HIV/STI testing

Our modelling suggests a substantial reduction in HIV incidence when MSM diagnosed as HIV-negative are offered PrEP and maintain continued use. Figure 1 and Table S2 in the supplementary material show that increasing PrEP uptake among eligible MSM to 60% and 90% would avert an additional 13.3 (IQR: 13.0-13.9) and 15.1 (IQR: 14.7-15.6) HIV infections per 100 persons over five years, respectively. The figure further demonstrates that even if PrEP uptake rate remained at the baseline level (44%), consistent PrEP use would still avert an additional 11.9 (IQR: 11.5-12.3) HIV infections per 100 persons over the same period.

**Figure 1:**
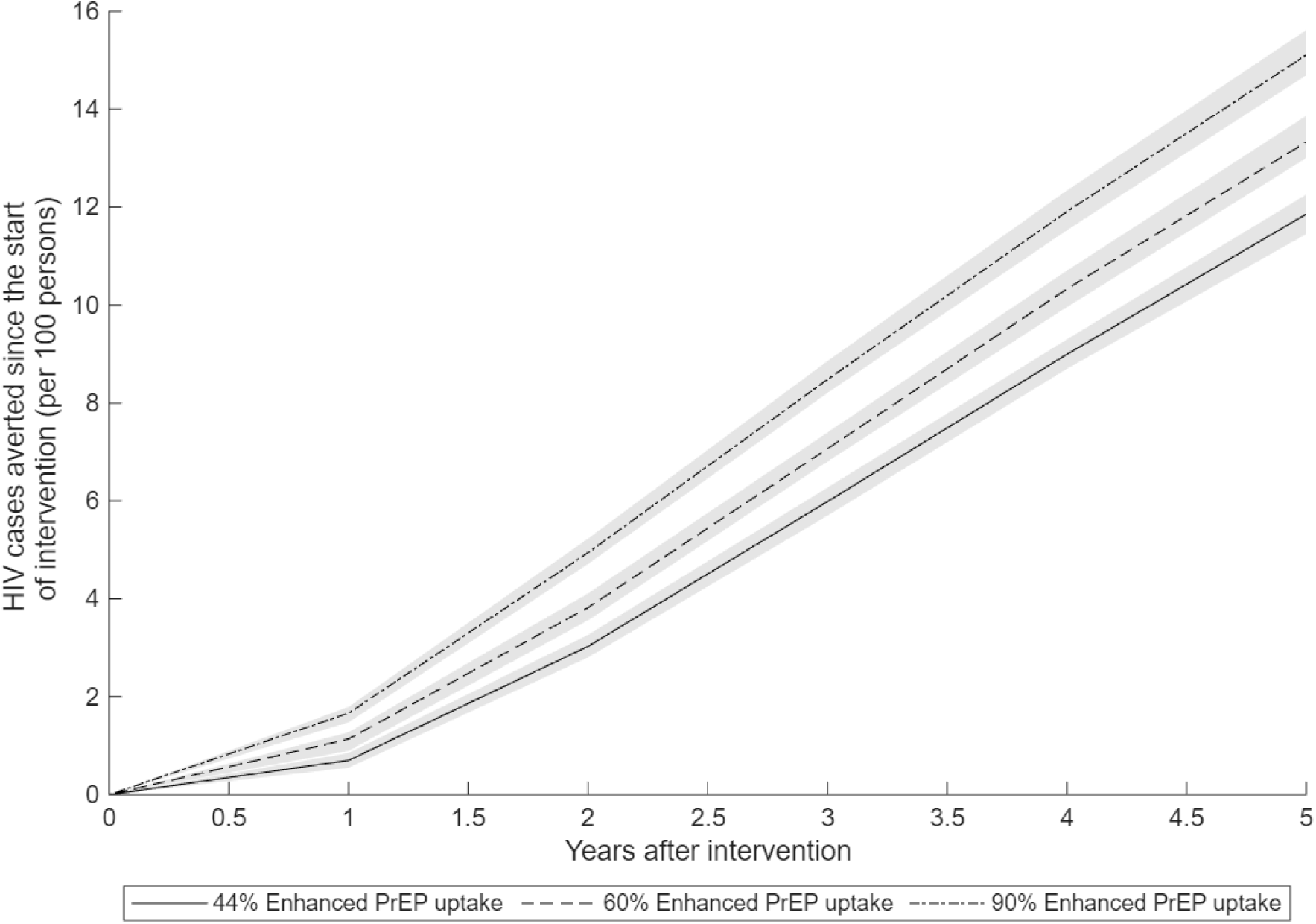
Projected number of additional HIV infections averted, compared with the baseline model, over time under enhanced PrEP uptake of 44%, 60%, and 90% among MSM in Bali. Lines show the median estimate across simulations and shaded regions indicate the interquartile range.

### Impact of increased HIV/STI testing coverage

Combining enhanced PrEP uptake with increased annual HIV and STI testing coverage among infrequently tested MSM produced additional reductions in HIV incidence. When 25% of this group received annual testing, 17.3 (IQR: 16.7-17.9) new HIV infections per 100 persons were averted over five years, compared with a reduction of 13.5 (IQR: 13.0-13.9) infections per 100 persons achieved through enhanced PrEP uptake alone. This translated into a 41.0% (IQR: 39.6-42.4%) reduction in HIV prevalence at five years.

Increased STI testing also led to substantial reductions in the prevalence of other STIs. Compared to the baseline model, STI prevalence at five years was reduced by 22.8% (IQR: 21.3-24.4%) for syphilis, 8.7% (IQR: 7.5-10.0%) for gonorrhoea, and 20.8% (IQR: 20.1-21.7%) for chlamydia when 25% of infrequently tested MSM received annual testing (Figure 2 and Table S3 in the supplementary material).

**Figure 2:**
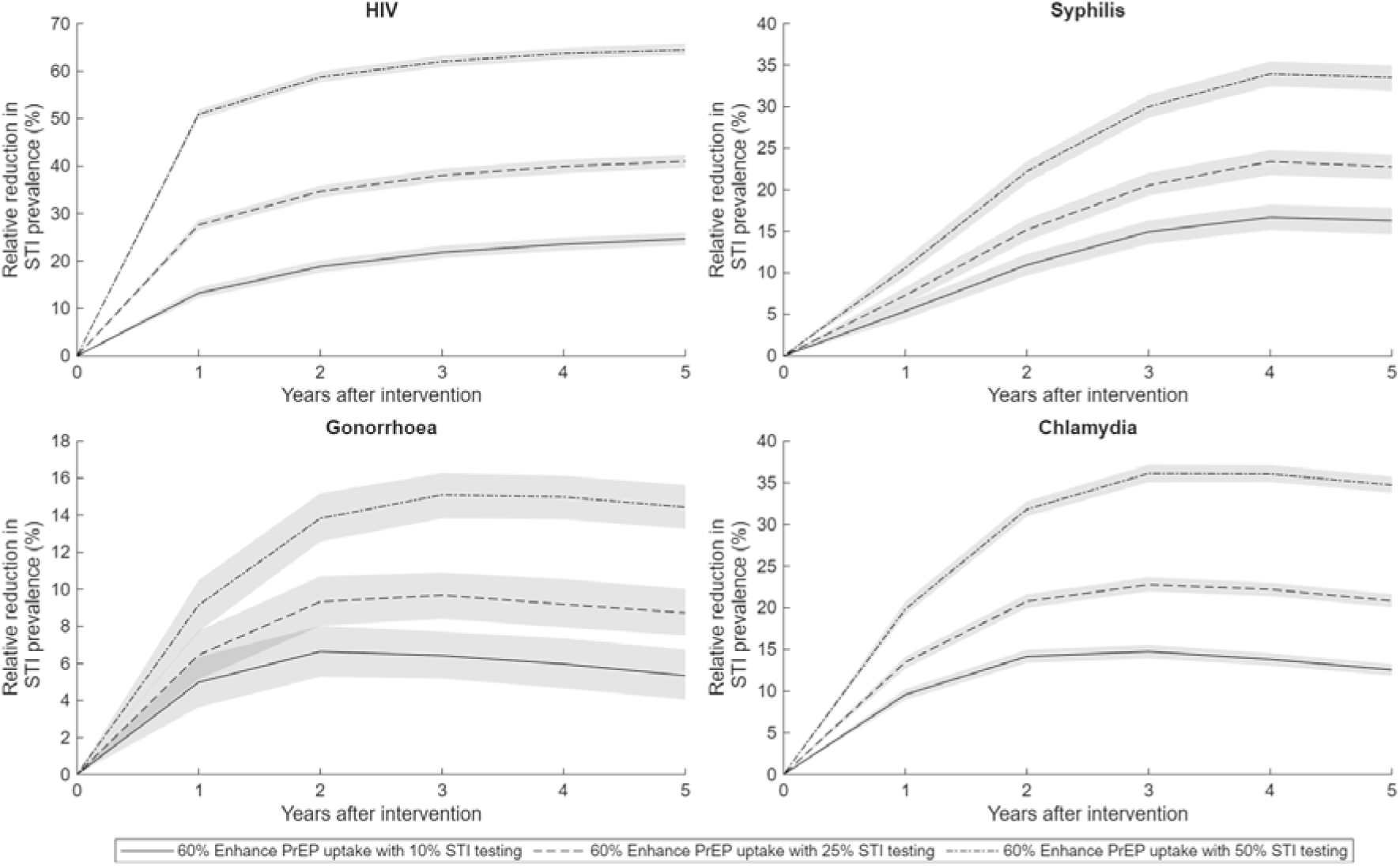
Projected relative reductions in HIV and STI prevalence over time under 60% enhanced PrEP uptake, with annual STI testing coverage increased to 10%, 25%, and 50% among infrequently tested MSM in Bali. Lines show the median estimate across simulations and shaded regions indicate the interquartile range.

## Discussion

Our modelling suggests that substantial reductions in HIV incidence and STI prevalence among MSM in Bali could be achieved through a combination of increased PrEP uptake and expanded HIV/STI testing coverage. Offering PrEP to all MSM who test HIV-negative could reduce HIV incidence by over 65% within five years. When combined with even modest increases in annual testing among infrequently tested MSM, the impact was amplified. HIV incidence reductions exceeded 70%, with significant reductions in syphilis, gonorrhoea, and chlamydia prevalence.

These findings support the implementation of an opportunistic PrEP delivery strategy, in which PrEP is offered to MSM already engaged in HIV and STI testing. Even when PrEP uptake was modelled at just 20% of eligible individuals, the intervention still resulted in nearly half of HIV infections being averted over five years compared with the status quo baseline model, highlighting the value of integrating PrEP into existing testing services.

PrEP alone had minimal impact on the incidence of non-HIV STIs. However, our model did not account for potential reductions in condom use associated with PrEP, which may in turn increase non-HIV STI incidence.^20^ Our results underscore the importance of expanding STI testing coverage, particularly among MSM who are infrequently tested. Increasing annual testing coverage among just 25% of this group could reduce syphilis, gonorrhoea, and chlamydia prevalence by 23%, 9%, and 21%, respectively. These reductions are likely driven by earlier detection and treatment, which interrupt transmission chains. Notably, because testing for gonorrhoea and chlamydia in Indonesia is predominantly syndromic, even modest increases in testing coverage (e.g., 10%) resulted in measurable benefits, indicating that incremental improvements in testing access can still yield meaningful public health gains.

The success of these interventions depends on several assumptions, including high adherence to PrEP and ART, minimal behavioural changes (e.g. condom usage) in sexual practices resulting from PrEP use, sustained engagement with testing services, and the availability of STI diagnostics and treatment. In practice, challenges such as stigma, limited access to testing kits, and the cost of STI diagnostics (particularly for gonorrhoea and chlamydia) may hinder implementation and the effectiveness of increases in testing.^2^ Evidence from the PRIA Bali study highlights some of these barriers, including low PrEP adherence and limited STI testing infrastructure.^3^ Addressing these challenges will be critical to achieving the modelled outcomes. Strategies such as point-of-care testing, community-based outreach, and integration of services into trusted community settings may help overcome these barriers.

This study has several limitations. First, the model assumes 100% adherence to PrEP and ART under enhanced PrEP uptake, which is an ambitious target given the low continuation rates of PrEP in Indonesia.^19^ Second, we did not account for increased HIV susceptibility due to STI co-infection,^21^ nor did we model potential behavioural changes (such as reduced condom use) among PrEP users.^20,22^ Although robust estimation of these effects was not possible due to limited data, these factors could attenuate the benefits of the interventions and increase the need for additional HIV and STI screening. Finally, while the model was calibrated to local data, surveillance gaps, particularly for gonorrhoea and chlamydia incidence, made it difficult to calibrate the epidemics of these infections and limits the precision of some estimates.

Our findings provide evidence that scaling up PrEP and STI testing among MSM in Bali could substantially reduce the burden of HIV and other STIs. These interventions are especially impactful when implemented together, and even modest improvements in testing coverage can yield significant public health benefits. To maximise impact, future efforts should focus on reducing stigma, improving access to affordable diagnostics, and ensuring sustainable delivery of integrated HIV/STI services.

## Data Availability

All data produced in the present study are available upon reasonable request to the authors

https://github.com/The-Kirby-Institute/Launcher_Indonesia

## Funding acknowledgment

This study was supported through a grant from amfAR, The Foundation for AIDS Research with support from the National Institute of Health’s (NIH) National Institute of Allergy and Infectious Diseases, Eunice Kennedy Shriver National Institute of Child Health and Human Development, National Cancer Institute, National Institute of Mental Health, National Institute on Drug Abuse, the National Heart, Lung, and Blood Institute, the National Institute on Alcohol Abuse and Alcoholism, the National Institute of Diabetes and Digestive and Kidney Diseases, and the Fogarty International Center, as part of the International Epidemiology Databases to Evaluate AIDS (IeDEA; U01AI069907). The Kirby Institute is funded by the Australian Government Department of Health and is affiliated with the Faculty of Medicine, University of New South Wales. This publication is the result of funding in whole or in part by the NIH. It is subject to the NIH Public Access Policy. Through acceptance of this federal funding, NIH has been given a right to make this manuscript publicly available in PubMed Central upon the Official Date of Publication, as defined by NIH. The content and views expressed are those of the authors and does not necessarily represent the official views of any of the governments or institutions mentioned above.

