## supplementary material for "Modelling the impact of enhanced PrEP and STI testing among men who have sex with men in Bali, Indonesia"

### A1. Model overview

A stochastic individual‑based mathematical model was developed to estimate the impact of increased HIV pre‑exposure prophylaxis (PrEP) uptake and expanded HIV/STI testing coverage among men who have sex with men (MSM) in Bali. The model captures transmission dynamics of HIV, syphilis, gonorrhoea, and chlamydia, and projects changes in incidence of all four infections over a 5‑year period.

The model simulates STI transmission among sexually active MSM represented as individuals embedded in a dynamic sexual partnership network that evolves over time. The primary model outcomes are incidence, defined as the number of new infections per person‑year, and prevalence within the MSM population. For each infection, a new infection is defined as occurring when an individual who was previously uninfected at all anatomical sites becomes infected at one or more sites. Model generated outcomes under intervention scenarios are compared with those generated by the status‑quo baseline model, with intervention outcomes reported in the Results section of the main manuscript.

The model represents a population of 14,000 MSM, based on 2012 population size estimates for Bali (the latest estimates available to date).^1^ Individuals may acquire HIV and/or syphilis through sexual contact with an infectious partner. Gonorrhoea and chlamydia are modelled as site‑specific infections, with independent infection of the penis and rectum by Neisseria gonorrhoeae and Chlamydia trachomatis. Infection status is updated daily throughout each simulation run.

### A2. Partnership network

Before STI transmission is initiated, dynamic partnership networks are generated stochastically and reused for all scenarios to enable direct comparison of intervention effects. The generated network describes partner formation and dissolution within each simulation run. The network is represented as a graph in which individuals are vertices and partnerships are edges. Partnerships are created and dissolved over time as relationships form and end.

We assumed that, over the course of one year, 2.2% of MSM have no new partners, 43.9% have 1-5 new partners, 15.9% have 6-10 new partners, and the remaining 37.8% have more than 10 partners, based on findings from Grierson et al.^2^ Research by Karang et al. has found that MSM in Bali have dense sexual networks and high levels of partnership concurrency.^3^ To reflect these findings, the network is developed with the following criteria for the 14,000 MSM modelled:

- 40.8% have casual partnerships only, with casual partnerships defined as partnerships lasting one day in which anal sex occurs.
- 28.5% have monogamous partnerships, defined as not having additional partners while already in a partnership.

To reproduce the sexual network density reported by Karang et al.,^3^ additional clustering constraints were imposed during network generation. Specifically, among connected partnership subnetworks containing four or more individuals within a 12-month period, the frequency of closed triads (where two partners of the same individual are also partnered with one another) was calibrated such that:

- 16% of subnetworks contain exactly one closed triad;
- 4% contain exactly two closed triads; and
- 0.8% contain three or more closed triads.

Because partnership networks are generated stochastically, 125 network realisations were generated to capture uncertainty in network structure. These realisations were shared across scenarios, with each scenario consisting of 8 simulation runs per network, resulting in 1,000 simulations per scenario. Each network consists of all partnerships formed and broken over a 30‑year period, with partnerships formed in the first year constituting a model burn‑in period and not used in transmission simulations or the results.

For regular partnerships, we assumed anal sex occurs three times per week, a broad assumption based on Indonesia‑specific data.^4^ We assumed casual partners have anal sex at the time the partnership is formed.

### A3. HIV/STI testing and treatment baseline

In this model, individuals are tested for HIV/STIs either through participation in routine STI screening (for asymptomatic individuals) or through active care‑seeking following symptom onset. Under routine testing in the status‑quo baseline model, we assumed a proportion of MSM undergo testing for STIs (testing for all four STIs at the same time) and HIV‑only testing. Based on findings from Morineau et al.,^5^ we assumed that 34.7% of MSM are tested for all STIs every three months and that 34.2% of MSM are tested for HIV annually, with 6% never having tested for HIV.

The diagnostic sensitivity of HIV, gonorrhoea, and chlamydia testing is 98% in the model. For syphilis, we assumed diagnostic sensitivity of 82% for primary infection, 99% for secondary infection, and 97% for tertiary infection.^6^ Symptomatic individuals seek treatment an average of 2.58 days (SD 1.49) after symptom onset, based on previous modelling studies.^7 8^ We assumed individuals with positive diagnoses initiate treatment immediately (or ART for HIV) and cease contributing to onward transmission. For non‑HIV infections, treated individuals return to the susceptible state and can be reinfected subsequently.

### A4. Natural history and transmission of STIs

Accurate estimates of STI transmissibility and natural history parameters, including site‑specific durations of infection, immunity, and per‑act transmission probabilities, are often unavailable or vary widely in the literature. In this model, most natural history parameters were determined through the model calibration process (See the **Model calibration** section). The parameter values obtained through calibration are listed in Table S1, with infection‑specific modelling details provided below.

#### HIV

Many individual‑based and agent‑based models have been developed to describe HIV transmission dynamics, with various levels of model complexity depending on the population groups in focus, intervention of interest, availability of data, and other factors. ^9^ In this study, the primary focus was on HIV/STI testing interventions, with the assumption that sustained reductions in HIV transmission are achieved following diagnosis through either PrEP initiation or ART. Given this aim, we have adapted a relatively simple structure to represent the natural history of HIV.

Figure S1 illustrates the natural history of HIV in the model. Individuals enter the population as HIV‑susceptible and may become infected following sexual contact with a partner with HIV. If undiagnosed and untreated, individuals progress to an infected stage and eventually to AIDS. Table S1 summarises the model parameters governing HIV transmission and disease progression.

In our study, HIV testing has two effects: a positive diagnosis leads to ART initiation, halting onward transmission, while under Enhanced PrEP uptake scenarios a negative diagnosis may result in PrEP initiation, reducing future acquisition risk.

Susceptible

Infected

Figure 0‑1

Figure 0‑2

AIDS

ART

PrEP

Figure S1: Schematic representation of HIV disease progression in the model. The red dotted line indicates the impact of testing, with PrEP initiation following a negative test and ART initiation following a positive test.

#### Syphilis

Syphilis has a complex multi‑stage natural history and may disseminate systemically.^10-13^ Due to the limited availability of anatomical site-specific data, syphilis was modelled as an individual-level infection rather than a site-specific infection. Consistent with previous studies,^10 14^ infection goes through a multi‑stage process, with stage-specific transition rates governing progression through disease stages. Figure S2 illustrates the syphilis natural history implemented in the model.

Individuals were assumed to be infectious during the incubation, primary, secondary, early latent, and recurrent stages. Transmission probability was reduced by 50% during early latent infection relative to primary and secondary syphilis (Table S1). Treatment during infectious stages cleared infection without conferring immunity, whereas treatment during latent, remission, or tertiary stages resulted in temporary immunity, with duration specified in Table S1.

Given the complexity of syphilis natural history and uncertainty surrounding the duration of individual disease stages, only the duration of secondary syphilis was directly calibrated. The durations of the incubation, primary, and early latent stages were fixed in proportion to values reported in previously published models.^10^ The resulting calibrated durations for all syphilis stages are presented in Table S1.
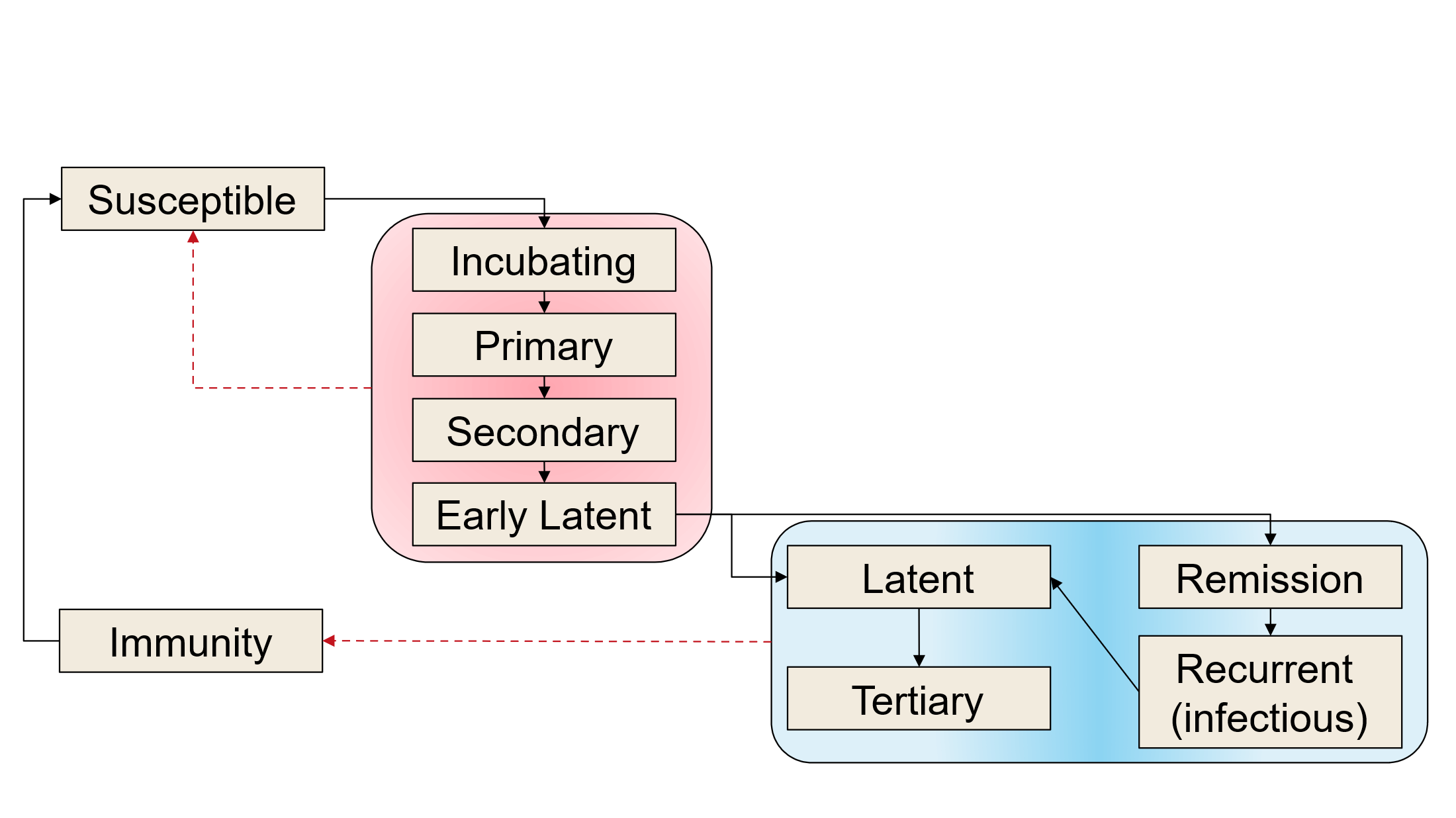

Figure S2: Schematic illustration of syphilis disease progression in the model. Individuals are infectious during exposed, primary, secondary, early latent, and recurrent stages. The red dotted line indicates the effect of treatment during each stage.

#### Gonorrhoea and chlamydia

Gonorrhoea and chlamydia are modelled as localised, anatomical site‑specific infections. Transmission can occur when an infectious anatomical site contacts a susceptible anatomical site during sexual activity (e.g. penile‑to‑rectal transmission during anal sex). Individuals may have concurrent infections at multiple anatomical sites.

Following exposure, infected sites enter a brief latent (non‑infectious) phase, assumed to last four days, before becoming infectious. Resulting infections can be symptomatic or asymptomatic and can resolve through spontaneous clearance or treatment. After spontaneous clearance, sites enter a short immunity period (assumed to last for seven days) before returning to susceptibility. Treatment clears infection at all sites and is assumed to result in immediate susceptibility. Figure S3 illustrates the disease progression of both STIs in the model. Model parameters describing gonorrhoea and chlamydia infection, transmission, symptom development, and clearance are presented in Table S1. Compared with gonorrhoea, chlamydia is assumed to have a lower per‑act transmission probability, longer duration of infection, and lower probability of symptomatic presentation, consistent with prior modelling studies.^15-18^

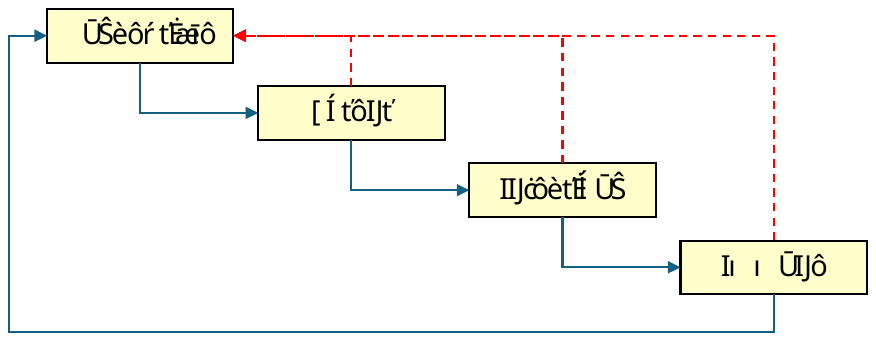

Figure S3: Schematic illustration of the course of infection for gonorrhoea and chlamydia in the model. The red dotted line represents the effects of treatment.

### A5. Model calibration

Data on other STIs among MSM in Bali, and in Indonesia more broadly, are limited. For HIV and syphilis, the model was calibrated using epidemiological estimates from the PRIA Bali study, which reported an HIV incidence of 5.2 per 100 person‑years (PY) (95% CI: 2.7-10.0) and a syphilis incidence of 9.4 per 100 PY (95% CI: 5.8-15.3).^19^ Within the PRIA Bali study, only baseline prevalence estimates were available for gonorrhoea and chlamydia, with rectal gonorrhoea prevalence reported at 8.0% and rectal chlamydia prevalence at 22.0%.^19^ However, the rectal gonorrhoea prevalence in PRIA Bali could be underestimated, as contemporaneous studies and surveys (such as the IBBS in 2011) suggested sustained prevalence of 20% or more.^20^ Accordingly, wide selection criteria were adopted for both gonorrhoea and chlamydia prevalence and incidence during calibration.

The parameters calibrated in the model include the transmission probabilities for each infection, duration of infection, and the probability of symptomatic infection for each STI (and for gonorrhoea and chlamydia, stratified by anatomical site). The prior distributions assigned to calibrated parameters as well as the values of constant parameters are listed in the *Prior distribution used for calibration* column of Table S1. Additional restrictions applied to selected parameters as follows:

- Only the duration of secondary syphilis was directly calibrated; durations of other syphilis stages were assumed to be proportional to those defined in a previously published model.^10^
- Data on anatomic site–specific chlamydia infection in men are limited; therefore, a wide prior distribution was used for parameter fitting, with the same prior applied to both urethral and rectal chlamydia infections.
- For both gonorrhoea and chlamydia, the duration of rectal infection was assumed to be longer than that of urethral infection. This assumption is consistent with most modelling studies (particularly for gonorrhoea, where a high proportion of male urethral infections are symptomatic).
- Chlamydia was assumed to have a lower per‑act transmission probability, longer duration of infection, and a lower probability of symptomatic presentation than gonorrhoea. These assumptions are consistent with previous modelling studies, including findings from Johnson et al.^15^

Parameter sets were drawn from the defined prior distributions and simulated in the model. Parameter sets were retained if the results from the corresponding simulation met the following criteria:

- HIV incidence between 2.7 and 10.0 per 100 PY and syphilis incidence between 5.8 and 15.3 per 100 PY, based on the 95% confidence intervals from PRIA Bali.
- Rectal gonorrhoea prevalence between 8% and 25%, and rectal chlamydia prevalence between 22% and 40%, based on PRIA Bali baseline estimates and IBBS 2011 data.

Retained parameter sets were combined to form an empirical prior distribution for subsequent calibration rounds. This process was repeated until 100 parameter sets meeting all calibration targets were retained. From the final parameter sets, 1,000 were resampled to generate the baseline model and all intervention scenarios presented in this study. The mean values and interquartile ranges of the calibrated parameters are reported in the *Final calibrated value/distribution* column of Table S1. The resulting distributions of model outputs (HIV and syphilis incidence, and rectal gonorrhoea and chlamydia prevalence) from selected parameters are shown in Figure S4.

Table S1: Model parameters used for HIV, syphilis, gonorrhoea, and chlamydia transmission and natural history. For calibrated parameters, values shown represent the median and interquartile range of the final calibrated parameter sets.

| Parameter | Final calibrated value/distribution | Prior distribution used for calibration | Source / notes |
| --- | --- | --- | --- |
| HIV |  |  |  |
| Durations of Infected stage (days) | Uniform (range = [3650,54750]) | Uniform (range = [3650,54750]) | ^21^ |
| Per‑act transmission probability | 0.019 (0.018 - 0.019) | Uniform (range = [0.01,0.05]) | Assumption |
| Syphilis (*Treponema pallidum*) |  |  |  |
| Durations of Incubating stage (days) | 25.8 (22.1 – 29.5) | Not calibrated – see notes | Set proportional to the duration of the secondary stage as defined in a published TP model.^10^ |
| Durations of Primary stage (days) | 55.3 (47.4 – 63.0) | Not calibrated – see notes |  |
| Durations of Secondary stage (days) | 126.3 (105.3 – 147.4) | Uniform (range = [90,150]) | ^10^ |
| Durations of Early Latent stage (days) | 361.0 (138.9 – 583.1) | Not calibrated – see notes | Set proportional to the duration of the secondary stage as defined in a published TP model. ^10^ |
| Durations of Latent stage (days) | Exponential (mean = 5475) | Not calibrated – see notes | ^10^ |
| Durations of Remission stage (days) | Exponential (mean = 180) | Not calibrated | Assumption^10^ |
| Durations of Recurrent stage (days) | Exponential (mean = 180) | Not calibrated | Assumption^10^ |
| Durations of Immunity stage (days) | Exponential (mean =1825) | Not calibrated | Assumption^10^ |
| Per‑act transmission probability | 0.030 (0.029 - 0.030) | Uniform (range = [0.01, 0.20]) | Assume to be reduced by 50% in Early Latent stage.^10^ |
| Probability of treatment‑seeking following symptom onset | 0.050 (constant) | Not calibrated | Assumption |
| Gonorrhoea (*Neisseria gonorrhoeae*) |  |  |  |
| Durations of Latent stage (days) | 4 (constant) | Not calibrated | Assumption |
| Durations of Infectious stage (days) | Urethral: 80.1 (78.3 - 81.1)  Rectal: 361.3 (358.3 - 361.7) | Urethral: Uniform (range = [60,180])  Rectal: Uniform (range = [60,365]) | ^7 15 22-24^ |
| Durations of Immune stage (days) | 7 (constant) | Not calibrated | Assumption |
| Per‑act transmission probability | Urethral: 0.930 (0.869 - 0.953)  Rectal: 0.999 (0.998 – 0.999) | Urethral: Uniform (range = [0.4,1.0])  Rectal: Uniform (range = [0.6,1.0]) | ^7^ |
| Probability of treatment‑seeking following symptom onset | Urethral: 0.998 (0.998 – 0.999)  Rectal: 0.334 (0.334 – 0.334) | Urethral: Uniform (range = [0.0,1.0])  Rectal: Uniform (range = [0.0, 0.4]) | ^7 25 26^ |
| Chlamydia (*Chlamydia trachomatis*) |  |  |  |
| Durations of Latent stage (days) | 4 (constant) | Not calibrated | Assumption |
| Durations of Infectious stage (days) | Urethral: 635.9 (612.9 - 675.6)  Rectal: 713.1 (693.1 - 714.6) | Uniform (range = [60,730]) | ^15 18 27 28^ |
| Durations of Immune stage (days) | 7 (constant) | Not calibrated | Assumption |
| Per‑act transmission probability | Urethral: 0.035 (0.034 - 0.035)  Rectal: 0.359 (0.356 - 0.375) | Uniform (range = [0.01,0.4]) | ^4^ |
| Probability of treatment‑seeking following symptom onset | Urethral: 0.099 (0.051 - 0.14)  Rectal: 0.099 (0.047 – 0.16) | Uniform (range = [0.0,0.2]) | ^15 26^ |

Table S2: Projected number of new HIV cases and cases averted (against status-quo) after five years under modelled scenarios. Values represent the median (IQR) number of HIV infections and infections averted per 100 individuals after five years across 1,000 simulations.

| Intervention | Number of new HIV cases | HIV cases averted |
| --- | --- | --- |
| Status-quo (no new interventions) | 26.5 (25.9 - 27.2) | Ref. |
| 44% Enhanced PrEP uptake | 14.5 (14.2 - 14.9) | 12.0 (11.5 - 12.4) |
| 60% Enhanced PrEP uptake | 13.1 (12.7 - 13.4) | 13.5 (13.0 - 14.0) |
| 90% Enhanced PrEP uptake | 11.2 (10.9 - 11.5) | 15.3 (14.8 - 15.8) |
| 60% Enhanced PrEP uptake with 10% STI testing | 11.4 (11.1 - 11.7) | 15.1 (14.6 - 15.6) |
| 60% Enhanced PrEP uptake with 25% STI testing | 9.2 (9.0 - 9.5) | 17.3 (16.7 - 17.9) |
| 60% Enhanced PrEP uptake with 50% STI testing | 6.3 (6.1 - 6.5) | 20.2 (19.6 - 20.8) |

Table S3: Projected relative reductions in HIV and STI prevalence at Year 5 under 60% enhanced PrEP uptake, with annual STI testing coverage increased to 10%, 25%, and 50% among infrequently tested MSM in Bali. Values represent the median (IQR) relative reduction in prevalence at Year 5, expressed as a percentage of prevalence under the status quo scenario, across 1,000 simulations.

| Intervention | HIV | Syphilis | Rectal Gonorrhoea | Rectal Chlamydia |
| --- | --- | --- | --- | --- |
| 60% Enhanced PrEP uptake with 10% STI testing | 24.7 (23.3 - 25.9) | 16.3 (14.6 - 17.9) | 5.3 (4.0 - 6.7) | 12.6 (11.9 - 13.3) |
| 60% Enhanced PrEP uptake with 25% STI testing | 41.0 (39.6 - 42.4) | 22.8 (21.3 - 24.3) | 8.7 (7.5 - 10.0) | 20.8 (20.1 - 21.7) |
| 60% Enhanced PrEP uptake with 50% STI testing | 64.5 (63.4 - 65.7) | 33.5 (31.9 - 35.0) | 14.4 (13.3 - 15.6) | 34.7 (33.8 - 35.8) |

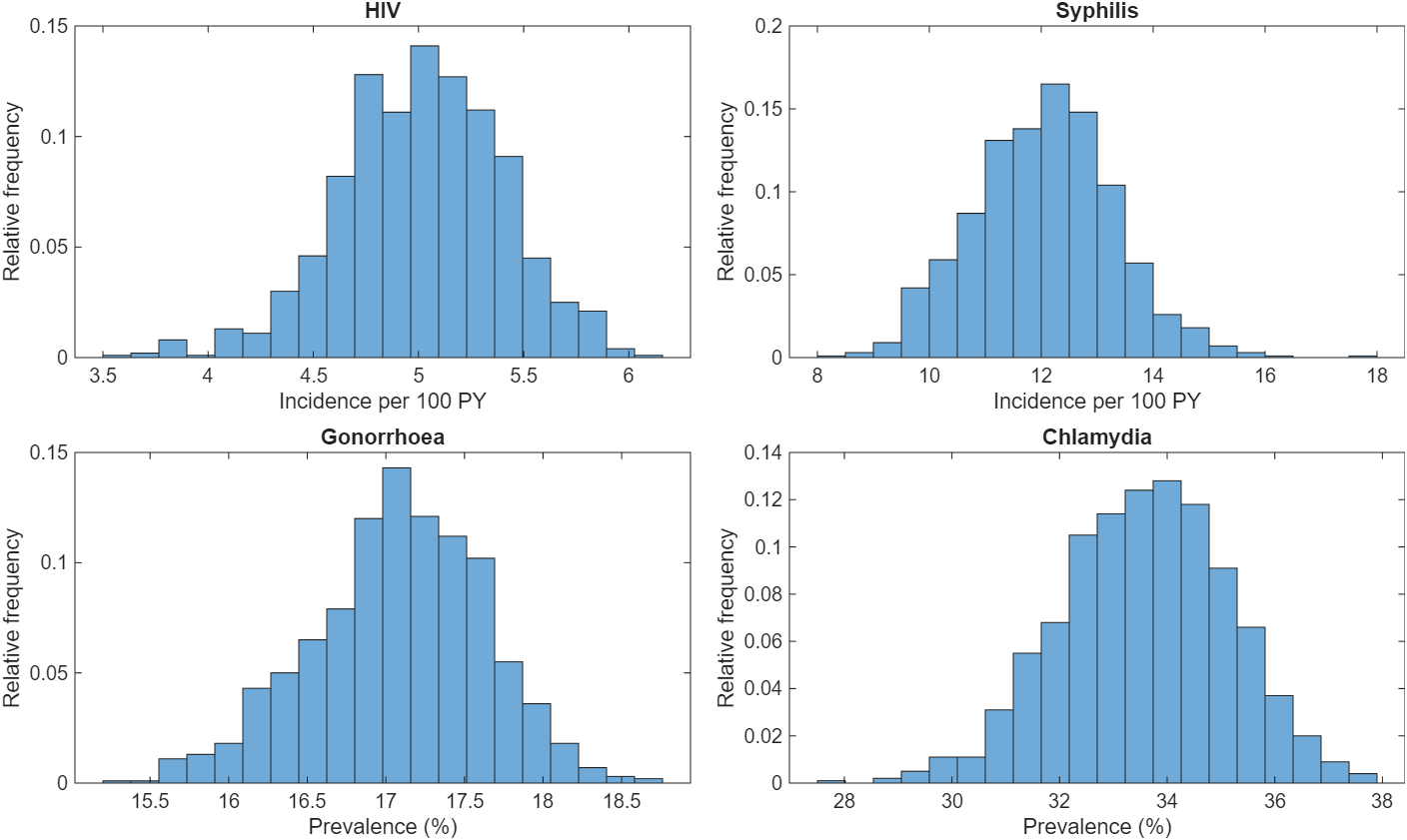

Figure S4: Distributions of baseline model outputs generated from the final calibrated parameter sets. Histograms show the distributions of HIV incidence, syphilis incidence, rectal gonorrhoea prevalence, and rectal chlamydia prevalence across accepted parameter sets.
